# Clinical equipoise, treatment preferences and safety concerns for intravenous glucocorticoid treatment in acute intracerebral hemorrhage: a multicenter survey of healthcare professionals

**DOI:** 10.64898/2026.12.17.26370774

**Authors:** Anouk G. van Lent, Ruben Dammers, Vera van Dun, Bob Roozenbeek, Diederik W Dippel, Floris H.B.M. Schreuder, Catharina J.M. Klijn, Annemijn M. Algra

## Abstract

**Background:** Intracerebral hemorrhage (ICH) is associated with substantial mortality and disability. Neuroinflammation contributes to secondary brain injury and represents a potential therapeutic target. Glucocorticoids have broad anti-inflammatory effects, but their role in ICH treatment remains controversial.

**Aims:** We assessed clinical equipoise among Dutch healthcare professionals involved in acute ICH treatment regarding intravenous glucocorticoids. Secondary aims were to assess personal treatment preferences, the need for a future randomized controlled trial (RCT), and to explore differences across subgroups.

**Methods:** We conducted a cross-sectional multicenter online survey among physicians, physician assistants, nurse practitioners, and nurses. Seven statements assessed beliefs regarding the benefits and harms of glucocorticoids, alternative anti-inflammatory treatments, personal treatment preferences, concerns about adverse effects and perceived need for an RCT. For statements assessing equipoise, neutral and ‘I do not know’ responses were classified as consistent with equipoise. Exploratory subgroup analyses were performed by professional role, clinical experience, sex, and hospital.

**Results:** Of 184 healthcare professionals who initiated the survey, 136 (73.9%) completed it, representing 35 hospitals. Across four statements addressing glucocorticoid benefits and harms and alternative treatments, 59.6%-72.8% of the respondents met the equipoise criteria. Two-thirds (65.4%) considered an RCT necessary. A minority (13.2%) expressed an explicit treatment preference, whereas 38.2% expressed concerns about glucocorticoid-related adverse effects. Nurses were less likely to express concerns about adverse effects than medical decision-making professionals, as were women compared with men.

**Conclusions:** Substantial uncertainty regarding intravenous glucocorticoid treatment in acute ICH suggests clinical equipoise at the community level, despite considerable concerns about adverse effects. Systematic assessment of clinical uncertainty and related treatment beliefs across the multidisciplinary clinical community may inform the design and preparation of future randomized trials.

## Introduction

Intracerebral hemorrhage (ICH) is a severe subtype of stroke associated with high mortality and long-term disability.^1, 2^ Secondary brain injury after ICH is partly mediated by neuroinflammation, contributing to blood–brain barrier disruption and perihematomal edema.^3, 4^ The interleukin-1β (IL-1β) signaling pathway plays an important role in this response and is a potential therapeutic target. IL-1 receptor blockade with anakinra is being investigated in phase II randomized clinical trials.^5, 6^ Glucocorticoids, which suppress IL-1β signaling alongside other inflammatory pathways, may offer a less costly alternative. However, potential benefits must be weighed against adverse effects, particularly hyperglycemia and infections. Current guidelines recommend against routine glucocorticoid use,^7, 8^ while the available trial evidence is largely derived from small studies conducted decades ago.^9^ Whether glucocorticoids offer a favorable benefit–risk balance in contemporary ICH care remains uncertain.

Beyond scientific uncertainty, trial readiness also depends on healthcare professionals’ treatment beliefs and preferences. Clinical equipoise refers to genuine uncertainty within the expert medical community regarding the comparative therapeutic merits of the treatments under investigation and provides an ethical basis for randomization.^10^ Although individual clinicians do not have to be indifferent, their treatment preferences may influence trial recruitment.^10, 11^ Assessing these perspectives before trial initiation may identify recruitment barriers. Clinical equipoise and treatment preferences regarding glucocorticoid treatment in acute ICH have not been assessed previously among healthcare professionals.

We aimed to assess clinical equipoise regarding intravenous glucocorticoid treatment to reduce secondary brain injury after acute ICH among healthcare professionals in the Netherlands. We also assessed personal treatment preferences, the perceived need for an RCT and differences across professional and hospital characteristics.

## Methods

### Data availability statement

The data supporting the findings of this study are available from the corresponding author upon reasonable request. The questionnaire is provided in Supplemental Appendix 1.

### Study design and participants

We conducted a cross-sectional, multicenter online survey among healthcare professionals involved in the acute care of patients with ICH in the Netherlands, reported according to the Consensus-Based Checklist for Reporting of Survey Studies (CROSS; Supplemental table S6).^12^

Eligible participants were physicians, physician assistants, nurse practitioners, and registered nurses in neurology, neurosurgery or intensive care at Dutch hospitals, proficient in Dutch. Participants were recruited by e-mail through existing mailing lists of the Dutch CONTRAST consortium and Neurovascular Working Group. In addition, the questionnaire was also promoted on LinkedIn (on the personal accounts of A.M.A. and V.v.D. and on the CONTRAST channel). We used convenience sampling without a formal sample size calculation. The response rate could not be calculated because the number of healthcare professionals reached was unknown.

The study was not subject to the Dutch Medical Research Involving Human Subjects Act because it involved neither an intervention nor prescribed behavior; formal ethics committee review was therefore not considered necessary. Participation was voluntary, and survey data were stored securely with access restricted to the research team.

### Survey development and data collection

We adapted a previously published clinical equipoise questionnaire^13^ to the context of intravenous glucocorticoid treatment after acute ICH. The questionnaire was pretested among 7 nurses, 9 PhD-students, 3 vascular neurologists and one researcher with experience designing questionnaires. Data were collected between November 18 and December 18, 2025, using Qualtrics (Qualtrics, Provo, UT, USA).

The questionnaire collected participants characteristics and included seven treatment-related statements and two open-ended questions. The statements addressed expected potential benefit or harm from glucocorticoid treatment (Q1 and Q2), alternative anti-inflammatory treatments (Q3), preference for glucocorticoids over standard care (Q4), personal treatment preference despite scientific uncertainty (Q5), concerns about adverse effects (Q6), and the perceived need for an RCT comparing intravenous glucocorticoids plus standard care with standard care alone (Q7). Response options were *strongly disagree*, *disagree*, *neutral*, *agree*, *strongly agree* or *I do not know*.

Participant characteristics included age, sex, years of clinical experience, professional role, specialty, hospital affiliation, and the number of patients with ICH treated in the preceding month. The optional open-ended questions addressed alternative anti-inflammatory treatments and recommendations for a future trial. Free-text recommendations concerning future trial design were analyzed descriptively.

### Outcomes and definition of clinical equipoise

Clinical equipoise was assessed using Q1–Q4. For these statements, *neutral* and *I do not know* responses were classified as consistent with equipoise; agreement or disagreement indicated absence of equipoise.

Personal treatment preference (Q5), concerns about adverse effects (Q6), and perceived need for an RCT (Q7) were analyzed separately. Agreement or strong agreement indicated an explicit treatment preference (Q5), concerns about adverse effects (Q6), or support for an RCT (Q7).

### Data analysis

Participant characteristics and survey responses were summarized descriptively. Continuous variables are presented as mean and standard deviation (SD) or median and interquartile range (IQR), as appropriate, and categorical variables as frequencies and percentages. The primary analysis included complete questionnaires. No duplicate responses were identified when comparing response patterns in SPSS.

Exploratory subgroup analyses of all seven statements were performed according to professional role (medical decision-making professionals [physicians, physician assistants and nurse practitioners] versus nurses), clinical experience (≤10 versus >10 years), sex (female versus male) and hospital type (university medical center versus other). Three respondents who did not disclose their sex were excluded from sex-based comparisons and sex-adjusted analyses. Subgroups were compared using the predefined classifications: equipoise (Q1–Q4), explicit treatment preference (Q5), concerns about adverse effects (Q6) and support for an RCT (Q7). Absolute risk differences (RDs) with 95% confidence intervals (CIs) were estimated using linear probability models with robust standard errors. All subgroup comparisons were adjusted for age and sex, except comparisons by sex, which were adjusted for age only. No adjustment for multiple comparisons was made because analyses were exploratory.

To assess the robustness of the findings, we compared the primary analysis with a sensitivity analysis including all available responses for each statement, regardless of questionnaire completion status. Finally, we performed an additional sensitivity analysis excluding the ‘I do not know’ responses from the equipoise definition for Q1-Q4, thereby classifying only neutral responses as consistent with equipoise. Analyses were performed using IBM SPSS Statistics version 32.0.0.0 (134).

### Analysis of free-text responses

Two researchers (A.v.L. and V.v.D.) independently assessed free-text responses using predefined topics and identified emerging themes. Illustrative quotations were selected, and A.M.A. reviewed the themes and quotations. No formal qualitative coding was performed.

## Results

### Participants

Of 184 healthcare professionals who initiated the survey, 136 completed it and 136 surveys were included in the primary analysis, representing 35 Dutch hospitals. Most respondents worked in neurology (124/136; 91.2%); 78/136 (57.4%) were female; and 82/136 (60.3%) worked in university medical centers. Participant characteristics are presented in Table 1.

**Table 1.** Participant characteristics.

|  | **Total<br>(N=136)** |
|---|---|
| Age, years, mean (SD) | 39.4 (11.1) |
| Female sex, n (%) | 78 (57.4) |
| **Professional role, n (%)** |  |
| Medical specialist | 59 (43.4) |
| Resident | 24 (17.6) |
| Physician-researcher | 3 (2.2) |
| Physician assistant | 10 (7.4) |
| Nurse practitioner | 5 (3.7) |
| Registered nurse | 35 (25.7) |
| **Specialty, n (%)** |  |
| Neurology | 124 (91.2) |
| Neurosurgery | 7 (5.1) |
| Intensive Care medicine | 5 (3.7) |
| **Clinical experience, years, n (%)** |  |
| <1 | 5 (3.7) |
| 1–5 | 45 (33.1) |
| 6–10 | 30 (22.1) |
| 11–20 | 31 (22.8) |
| >20 | 25 (18.4) |
| **ICH exposure, n (%)** |  |
| 0-2 patients | 35 (25.7) |
| 3-5 patients | 60 (44.1) |
| 6-10 patients | 34 (25.0) |
| 11-20 patients | 1 (0.7) 6 (4.4) |
| >20 patients | 1 (0.7) |
| **Hospital type, n (%)** |  |
| University medical center | 82 (60.3) |
| Other hospital | 54 (39.7) |

Abbreviation:  n, number; SD, standard deviation; ICH, intracerebral hemorrhage.

### Survey responses

Responses are presented in Table 2 and Figure 1. Clinical equipoise was observed in 59.6%– 72.8% of respondents for Q1–Q4. An explicit personal treatment preference was reported by 18/136 (13.2%), concerns about adverse effects by 52/136 (38.2%), and 89/136 (65.4%) supported the need for an RCT comparing intravenous glucocorticoids plus standard care with standard care alone.

**Figure 1.**
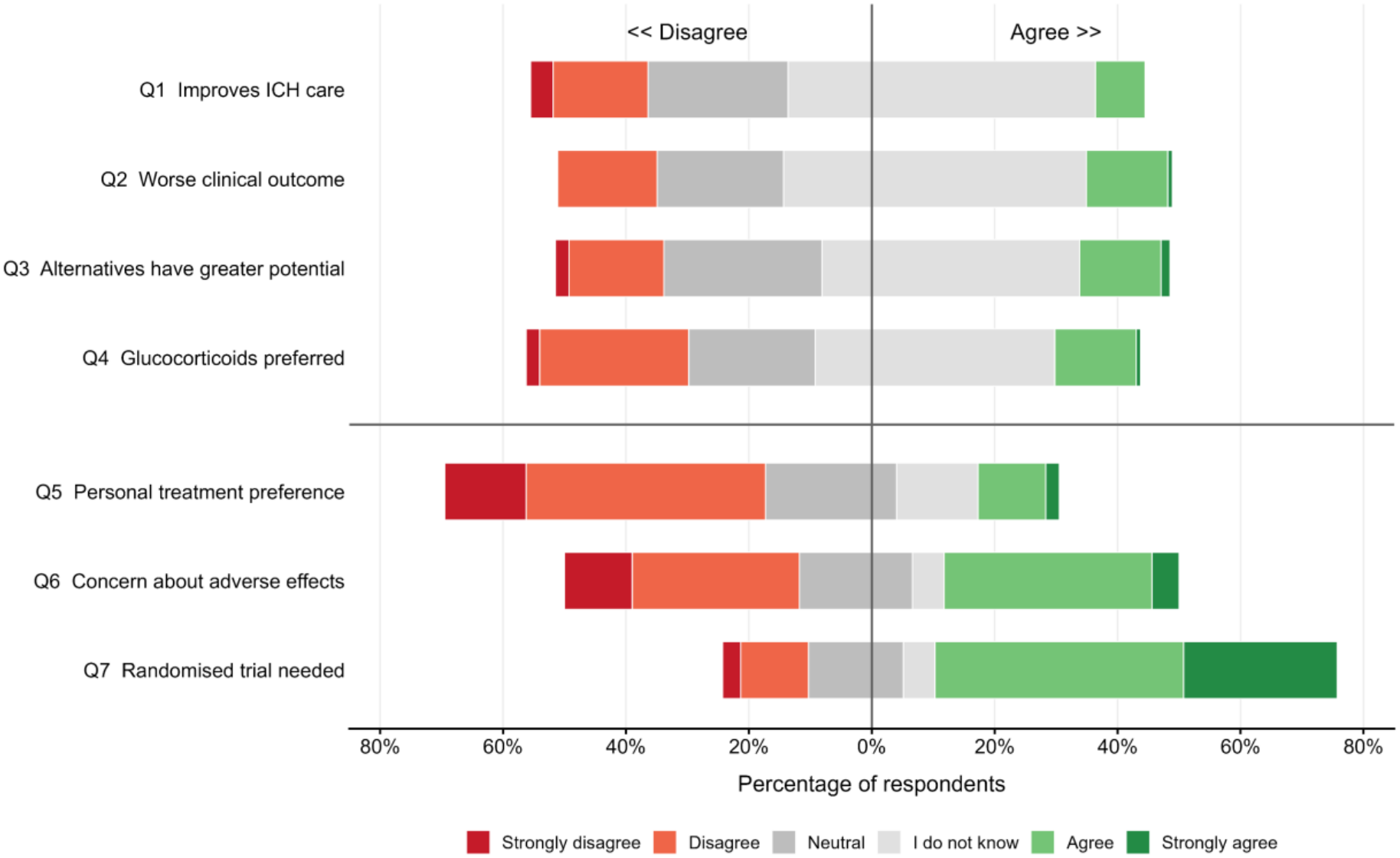
Distribution of responses to the seven survey statements. Responses are shown as percentages of the 136 participants included in the primary analysis. For Q1–Q4, neutral and ‘I do not know’ responses were predefined as consistent with clinical equipoise. Q5, Q6, and Q7 assessed personal treatment preference, concerns about adverse effects, and perceived need for a randomized controlled trial, respectively, and were not included in the definition of clinical equipoise. Abbreviations: ICH, intracerebral hemorrhage.

**Table 2.**
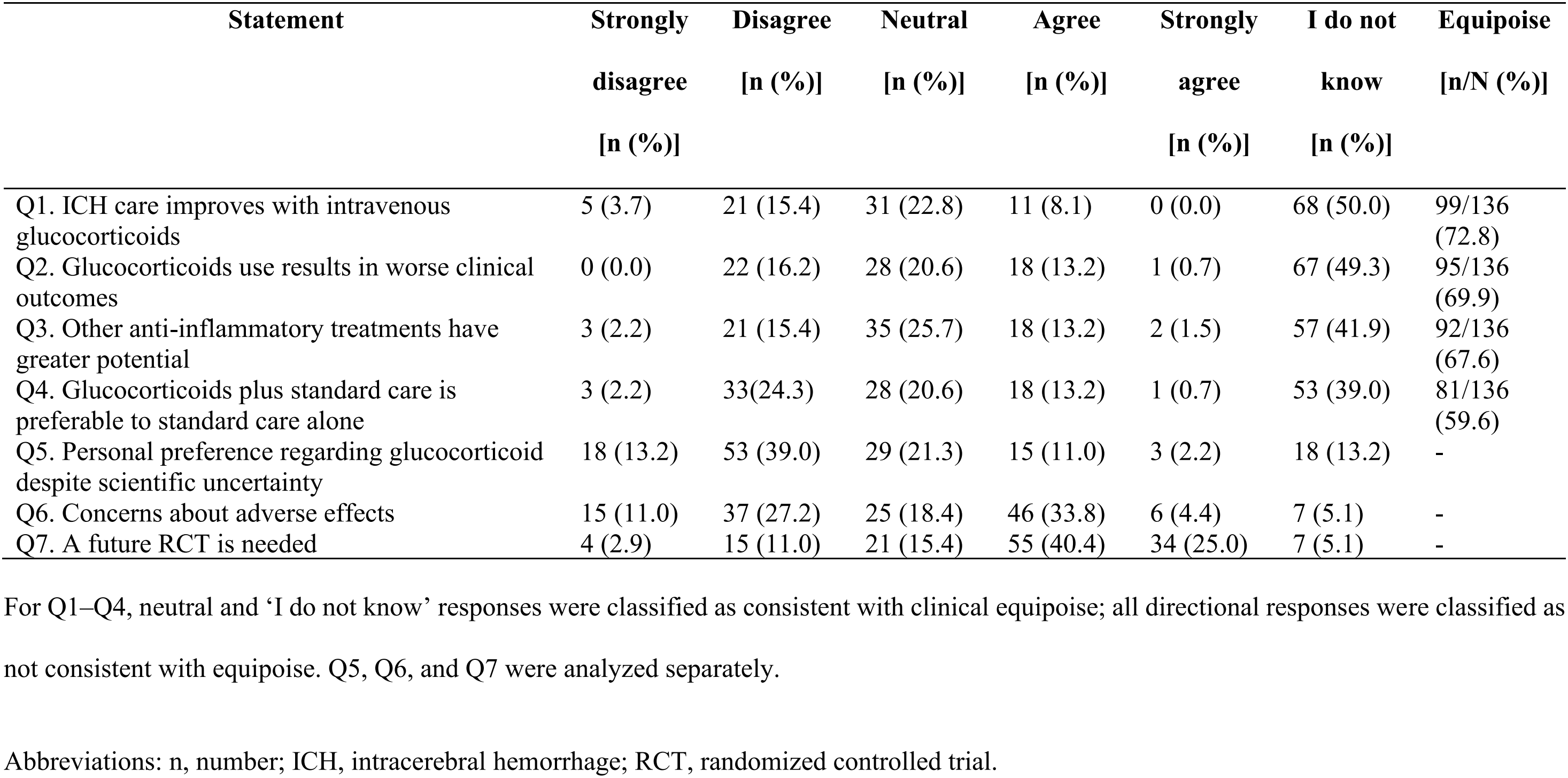
Distribution of responses to the seven survey statements.

| **Statement** | **Strongly disagree [n (%)]** | **Disagree [n (%)]** | **Neutral [n (%)]** | **Agree [n (%)]** | **Strongly agree [n (%)]** | **I do not know [n (%)]** | **Equipoise [n/N (%)]** |
|---|---|---|---|---|---|---|---|
| Q1. ICH care improves with intravenous glucocorticoids | 5 (3.7) | 21 (15.4) | 31 (22.8) | 11 (8.1) | 0 (0.0) | 68 (50.0) | 99/136 (72.8) |
| Q2. Glucocorticoids use results in worse clinical outcomes | 0 (0.0) | 22 (16.2) | 28 (20.6) | 18 (13.2) | 1 (0.7) | 67 (49.3) | 95/136 (69.9) |
| Q3. Other anti-inflammatory treatments have greater potential | 3 (2.2) | 21 (15.4) | 35 (25.7) | 18 (13.2) | 2 (1.5) | 57 (41.9) | 92/136 (67.6) |
| Q4. Glucocorticoids plus standard care is preferable to standard care alone | 3 (2.2) | 33(24.3) | 28 (20.6) | 18 (13.2) | 1 (0.7) | 53 (39.0) | 81/136 (59.6) |
| Q5. Personal preference regarding glucocorticoid despite scientific uncertainty | 18 (13.2) | 53 (39.0) | 29 (21.3) | 15 (11.0) | 3 (2.2) | 18 (13.2) | - |
| Q6. Concerns about adverse effects | 15 (11.0) | 37 (27.2) | 25 (18.4) | 46 (33.8) | 6 (4.4) | 7 (5.1) | - |
| Q7. A future RCT is needed | 4 (2.9) | 15 (11.0) | 21 (15.4) | 55 (40.4) | 34 (25.0) | 7 (5.1) | - |

For Q1–Q4, neutral and ‘I do not know’ responses were classified as consistent with clinical equipoise; all directional responses were classified as not consistent with equipoise. Q5, Q6, and Q7 were analyzed separately.
Abbreviations: n, number; ICH, intracerebral hemorrhage; RCT, randomized controlled trial.

### Subgroup analyses

In our exploratory subgroup analyses we found that nurses expressed fewer concerns about adverse effects of glucocorticosteroids than medical decision-making professionals (14.3% vs 46.5%; adjusted RD −27.5 percentage points, 95% CI −44.3 to −10.6), as did women compared with men (26.9% versus 52.7%; adjusted RD −25.9 percentage points, 95% CI −42.5 to −9.4; Supplemental table S1). In addition, women provided more often responses consistent with equipoise for Q3 (greater potential of alternative anti-inflammatory treatments) than men (73.1% vs 58.2%; adjusted RD 16.4 percentage points, 95% CI 0.2 to 32.6).

### Sensitivity analysis

Sensitivity analyses including all available responses (184 for Q1 to 146 for Q7) showed generally similar patterns to the primary analysis (Supplemental table S2). In a sensitivity analysis excluding the ‘I do not know’ responses from the equipoise definition and the total number of respondents, 33.7%–45.6% of the respondents were neutral across Q1–Q4 (Supplemental table S3).

### Free-text responses

Of 45 respondents providing free-text recommendations, 42 provided sufficiently detailed comments for analysis. The most frequent topics were study design and informed consent (n=17), information provision (n=15), and implementation in clinical practice (n=11). Additional topics and illustrative responses are presented in Supplemental table S4.

Of the 20 respondents (14.7%) who considered alternative anti-inflammatory treatments potentially more beneficial, 11 specified an alternative treatment in the optional free-text question. The treatments mentioned are presented in Supplemental table S5.

## Discussion

In this multicenter survey of Dutch healthcare professionals involved in acute ICH care, we found substantial clinical equipoise regarding intravenous glucocorticoid treatment and few explicit personal treatment preferences (13.2%). Concerns about potential adverse effects were more common (38.2%) and varied according to sex and professional role. Approximately two-thirds considered a future RCT comparing intravenous glucocorticoids plus standard care with standard care alone necessary.

Clinical equipoise reflects uncertainty within the expert medical community rather than individual indifference and is generally inferred from scientific evidence rather than assessed directly.^10, 11^ Despite guidelines recommending against routine glucocorticoid use in ICH, we found substantial clinical equipoise alongside concerns about adverse effects, illustrating that scientific uncertainty, guideline recommendations, and clinical beliefs do not necessarily align.^7, 8^

Treatment preferences and concerns about adverse effects provide related but distinct perspectives on clinical uncertainty. Only 18/136 (13.2%) respondents reported an explicit personal treatment preference, whereas 52/136 (38.2%) expressed concerns about adverse effects. Although concerns about harm do not necessarily constitute an explicit treatment preference, they may reflect underlying treatment beliefs that influence clinicians’ willingness to randomize.

In acute ICH, where patients are particularly vulnerable to complications, concerns about glucocorticoid-associated hyperglycemia and infections may weigh heavily in treatment decisions. While insufficient trial evidence has limited routine glucocorticoid use, concerns about potential harm may also have contributed to the reluctance to initiate new large-scale trials.^7, 8^

More targeted anti-inflammatory treatments may offer alternatives with potentially fewer off-target effects. Anakinra, investigated in the phase II BLOC-ICH^6^ and the ongoing ACTION trial, is one example, although its treatment costs must also be considered.^5^ Among respondents who suggested alternative treatments, interleukin-targeted therapies were mentioned most frequently. However, the small number of responses precludes conclusions about broader treatment preferences.

Underlying beliefs deserve attention when preparing trials. In a recent UK survey on recruitment to a future ICH platform trial, clinicians’ treatment preferences were the most frequently reported clinician-level barrier (35/73, 47.9%).^14^ A study across six RCTs in different clinical specialties, including oncology and surgery, also demonstrated how clinicians’ views could influence recruitment discussions through treatment recommendations, imbalanced descriptions of interventions and personal opinions about the trial outcomes. ^15^ Assessing explicit preferences and underlying concerns may therefore help anticipate recruitment barriers, even when community-level equipoise appears substantial.

Concerns about adverse effects differed according to professional role and sex, despite broadly similar levels of clinical equipoise. Nurses were less likely to express concerns about adverse effects than medical decision-making professionals (14.3% versus 46.5%). Similarly, women were less likely to express concerns than men (26.9% versus 52.7%). Both differences remained after adjustment for age and sex where applicable, with some attenuation observed for the association with professional role. These differences may reflect professional responsibilities, clinical experience, or differing perspectives on treatment-related risks. Given the exploratory nature of these analyses and the relatively small subgroup sizes, these findings should be interpreted cautiously. These findings highlight the value of different professional perspectives in trial preparing.

Several limitations should be considered. First, convenience sampling through the CONTRAST network and LinkedIn may have selected professionals with a particular interest in ICH or research, and the response rate was unknown. The predominance of neurology professionals also limits generalizability to other specialties involved in ICH care. Second, small subgroup sizes and multiple exploratory comparisons limit the interpretation of subgroup findings. Third, classifying neutral and ‘I do not know’ responses as consistent with equipoise may have combined genuine uncertainty with insufficient knowledge or experience. Fourth, the adapted equipoise questionnaire has not been formally validated in this population. Finally, 48 of 184 participants who initiated the questionnaire were excluded from the primary analysis, although results based on all available responses were descriptively similar.

Strengths include participation from 35 Dutch hospitals and the assessment of multiple dimensions of uncertainty, treatment preferences and perceived need for an RCT. This enabled us to distinguish uncertainty about comparative treatment effects from directional treatment beliefs.

Our findings may inform not only the decision to pursue a trial of intravenous glucocorticoids in acute ICH, but also its design. Concerns about adverse effects may favor a phase II trial addressing safety before considering a large-scale efficacy trial. In addition, these results also have broader implications for trial readiness. Conventional site-readiness frameworks focus largely on infrastructure, staffing, study processes, and governance, while recruitment research also considers clinical-team and study-design factors.^14, 16–18^ Direct assessment of clinical equipoise and prior treatment beliefs may complement these approaches. A site may be organizationally ready for a trial while clinicians hold beliefs that could affect engagement with randomization. Trial support does not equal willingness to randomize. Assessing this ‘human trial context’ before recruitment may reveal barriers overlooked by conventional feasibility assessments. In conclusion, we identified substantial uncertainty regarding intravenous glucocorticoid treatment in acute ICH, corresponding with clinical equipoise at the community level, , alongside considerable concerns about potential adverse effects. Our findings illustrate how direct assessment of clinical uncertainty and related treatment beliefs across the multidisciplinary clinical community may inform the design and preparation of future randomized trials.

## Data Availability

All data produced in the present study are available upon reasonable request to the authors.

## Acknowledgment

None.

## Study Funding

None.

## Disclosure

The authors declare no competing interests.

## Supplemental material

Tables S1–S5

Supplemental Appendix 1: English Translation of the Clinical Equipoise Questionnaire CROSS Reporting Checklist

## Appendix

**Supplemental Table S1.**
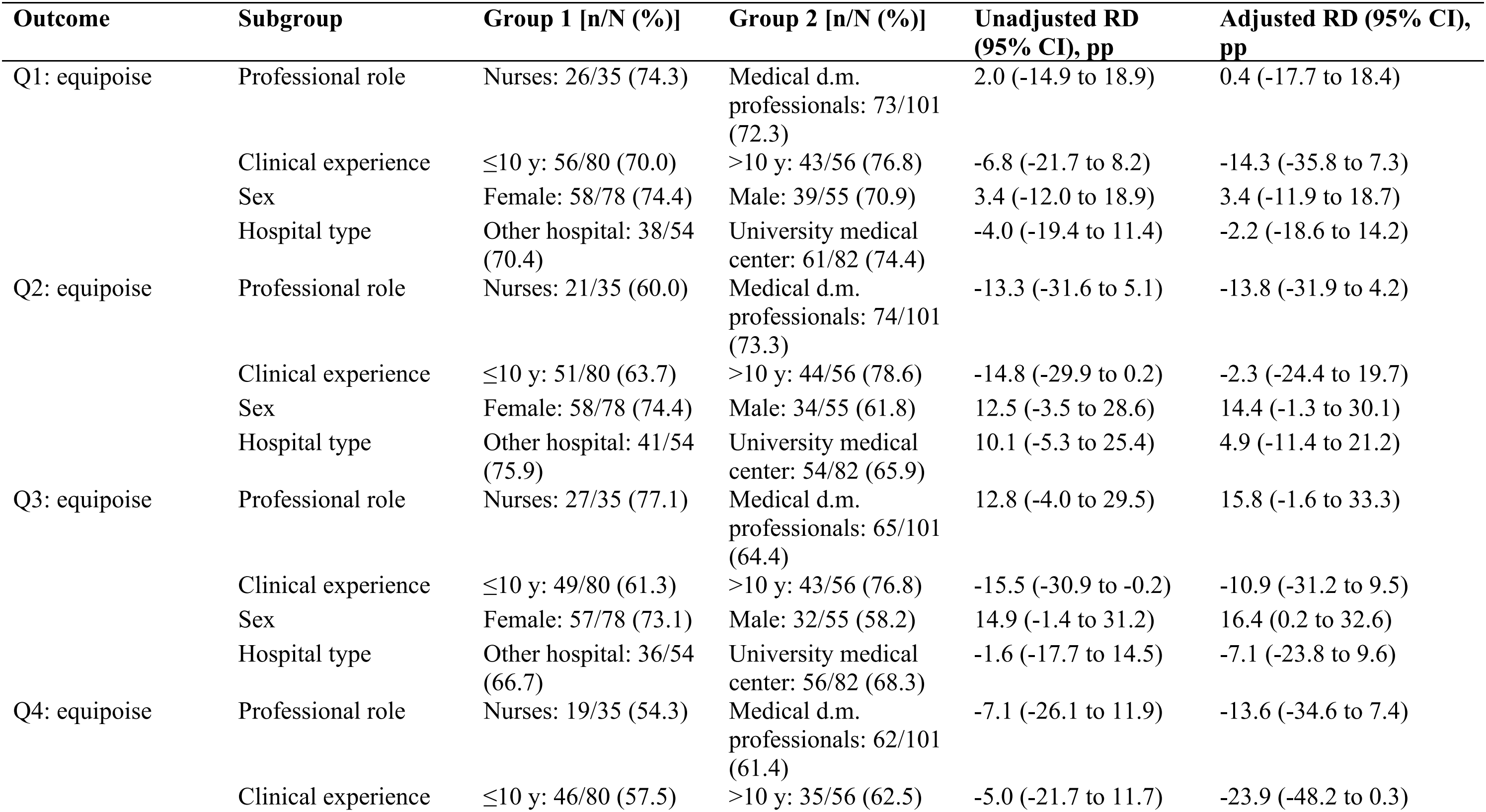
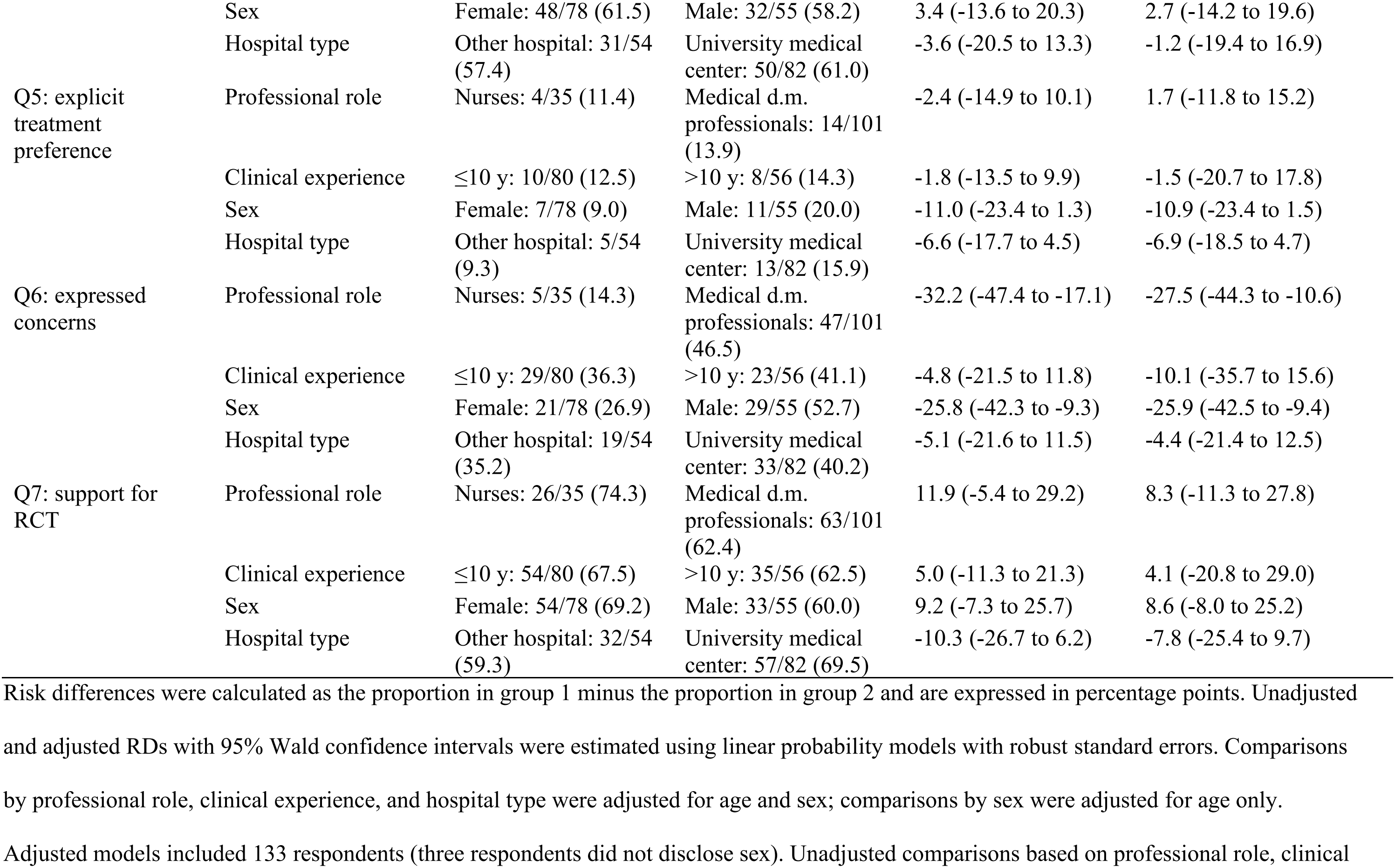
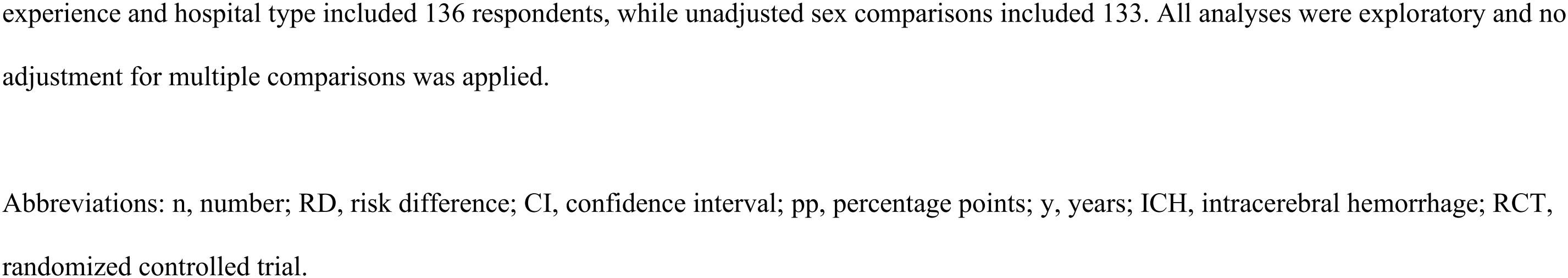
Exploratory subgroup analyses.

**Supplemental Table S2.**
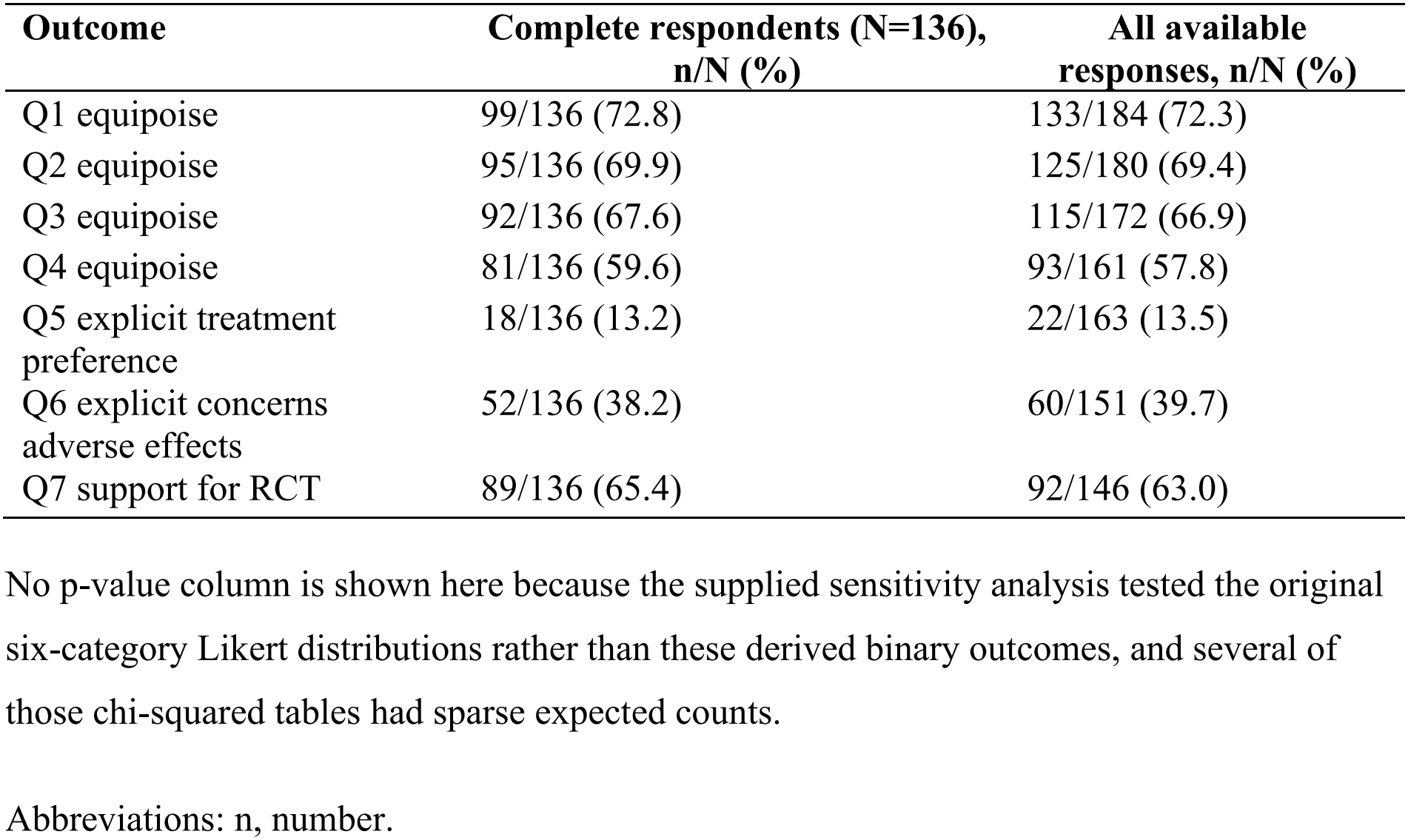
Sensitivity analysis.

**Supplemental Table S3.**
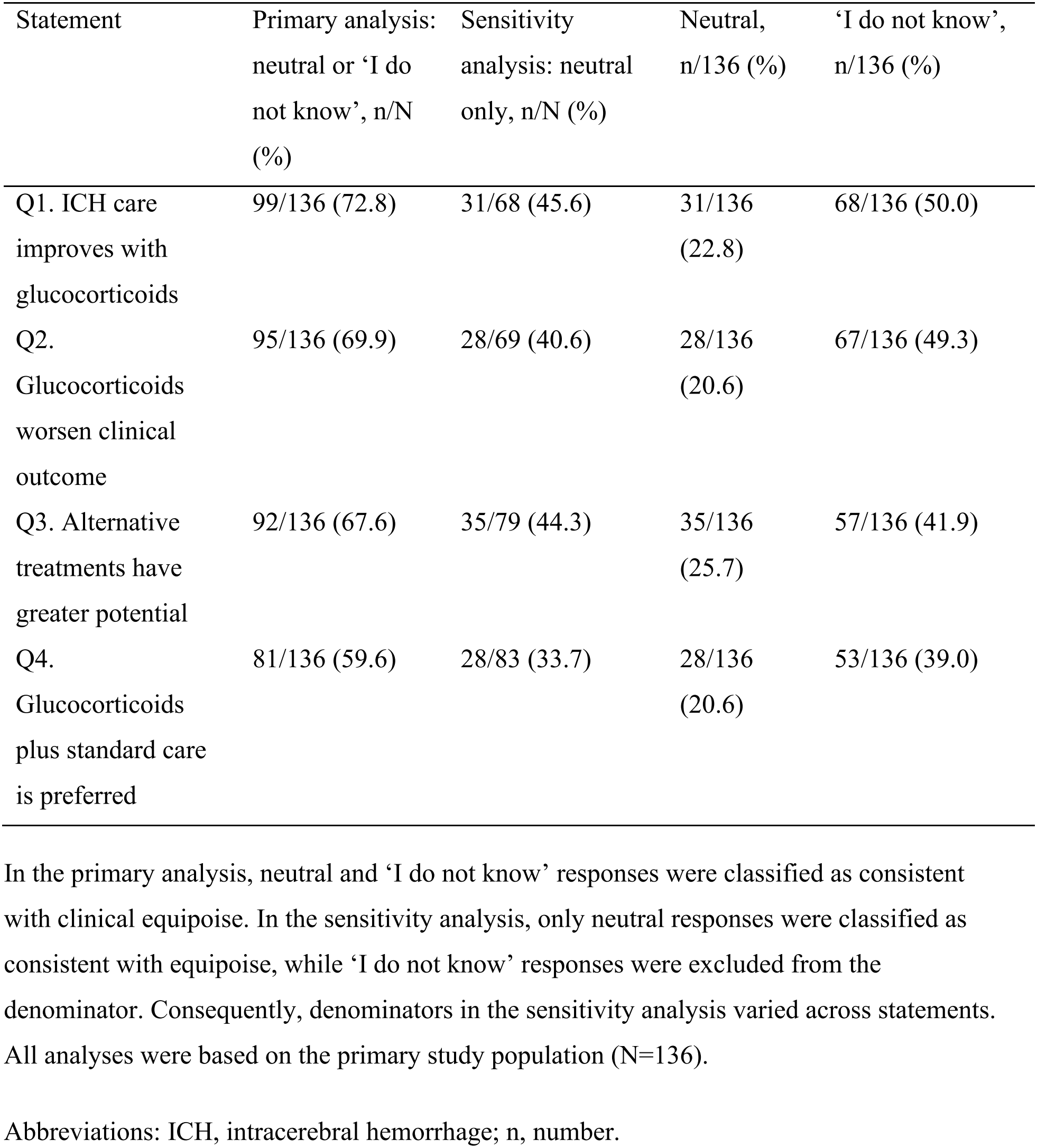
Sensitivity analysis of clinical equipoise classification excluding ‘I do not know’ responses.

**Supplemental Table S4.**
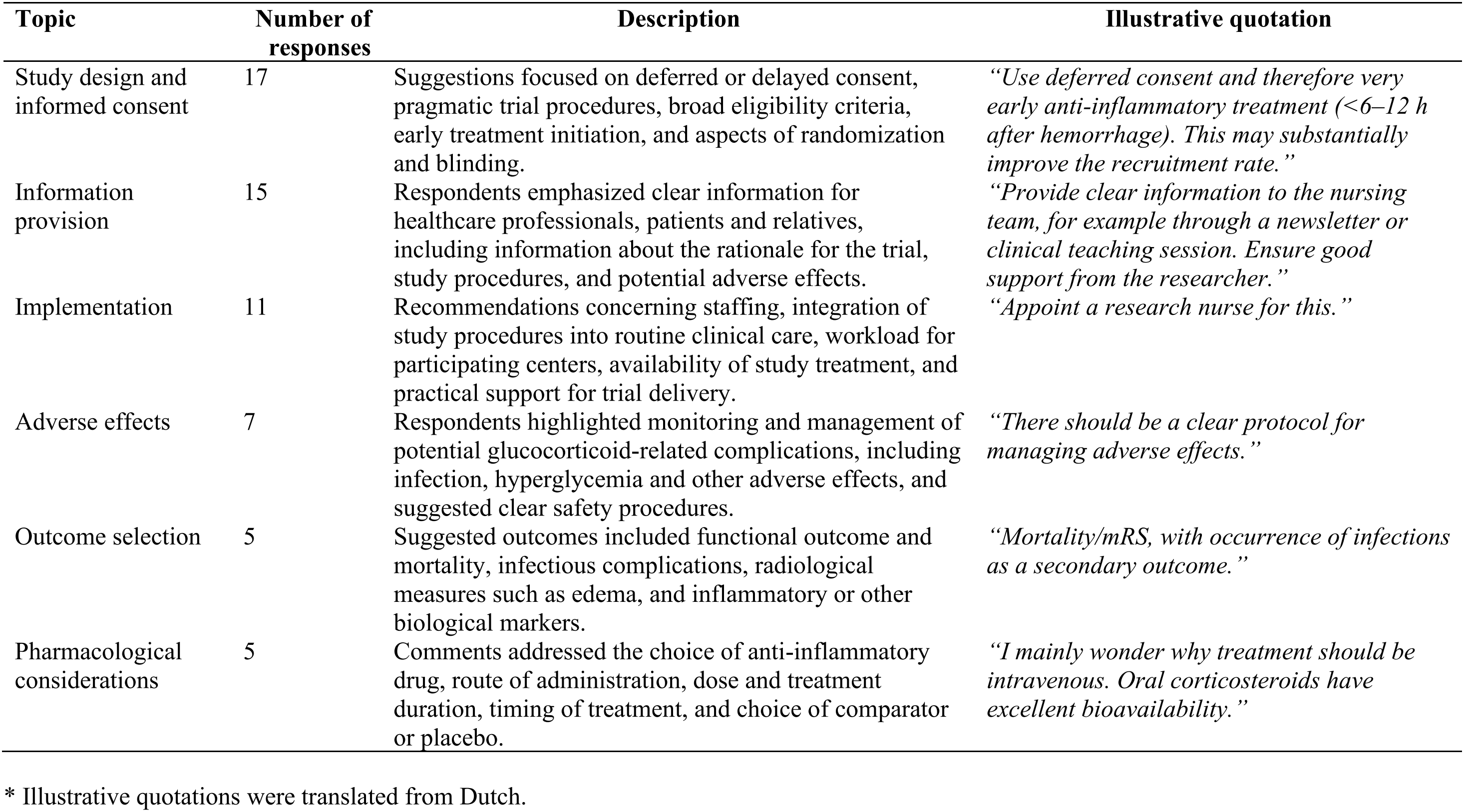
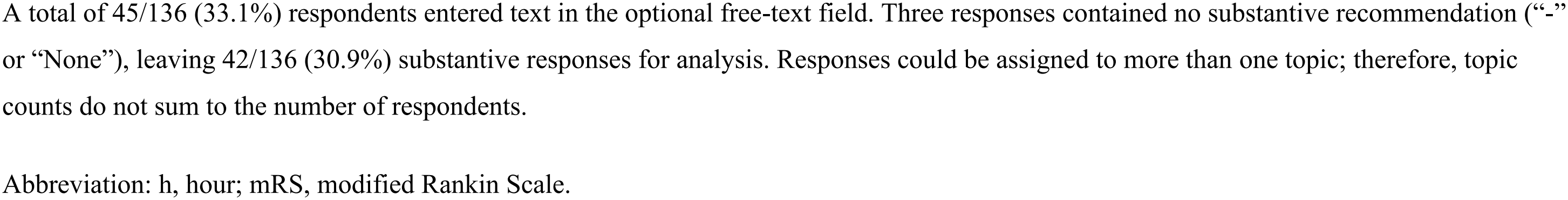
Free-text recommendations for a future trial.

**Supplemental Table S5.**
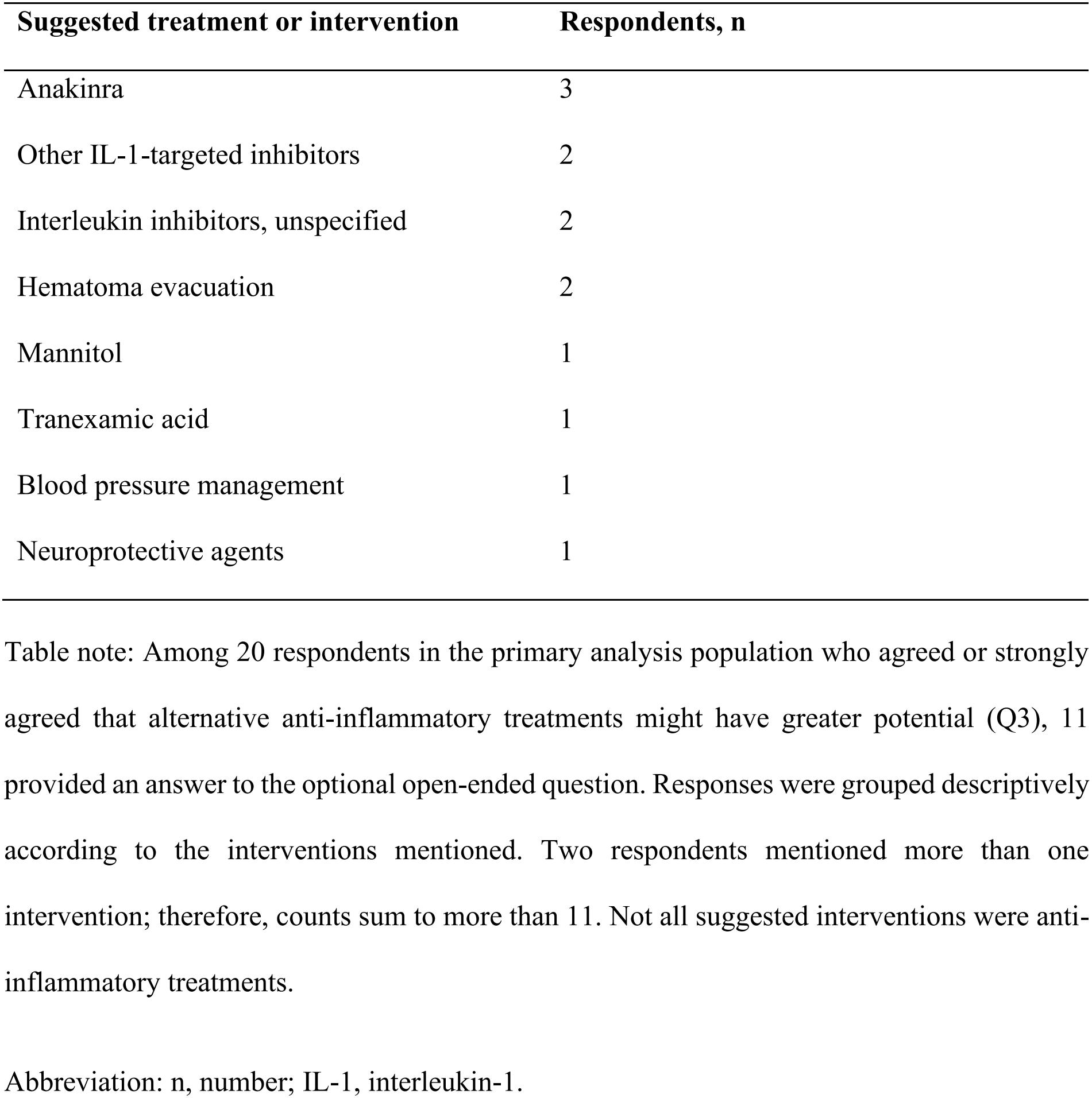
Treatments suggested in response to the optional open-ended question on alternative therapies.

### Supplemental Appendix 1. The complete English translation of the questionnaire

The questionnaire was administered in Dutch. The English version below is provided for publication purposes.

#### Part 1: Statements on Scientific Uncertainty

The statements below concern whether there is sufficient scientific uncertainty to justify conducting a new randomized trial of intravenous glucocorticosteroids in the acute phase after intracerebral hemorrhage.

For each statement, please indicate the extent to which you agree or disagree.

Response options: 1 = Strongly disagree 2 = Disagree 3 = Neutral 4 = Agree 5 = Strongly agree 6 = I do not know

1. The care of patients with intracerebral hemorrhage improves when these patients receive acute treatment with intravenous glucocorticosteroids.

2. Patients with intracerebral hemorrhage who receive intravenous glucocorticosteroids in addition to standard treatment in the acute phase have a worse clinical outcome than patients who receive standard treatment alone.

3. In addition to intravenous glucocorticosteroids, there are other acute anti-inflammatory treatments with greater potential to reduce brain injury caused by acute inflammatory responses after intracerebral hemorrhage.

If “Agree” or “Strongly agree” is selected, proceed to question 4.

4. Which acute treatment(s) do you consider to have greater potential? Open-ended question; optional.

5. Treatment with intravenous glucocorticosteroids in addition to standard treatment is preferable to standard treatment alone for patients with intracerebral hemorrhage.

6. I have a personal preference regarding the use of glucocorticosteroids in patients with intracerebral hemorrhage, even though there is scientific uncertainty on this topic.

7. I am afraid of the adverse effects of intravenous glucocorticosteroids in patients with intracerebral hemorrhage.

8. A randomized trial comparing intravenous glucocorticosteroids in addition to standard treatment with standard treatment alone is needed.

#### Part 2: General Characteristics

The following questions concern general characteristics. This information will help us better understand and contextualize the results of this study. These data will be used exclusively for research purposes.

9. In which hospital do you work?

Multiple-choice question; 8 response options.

1. University Medical Center Utrecht (UMC Utrecht)
2. Amsterdam University Medical Center (Amsterdam UMC)
3. Maastricht University Medical Center (Maastricht UMC)
4. University Medical Center Groningen (UMCG)
5. Erasmus MC
6. Radboud University Medical Center (Radboud UMC)
7. Leiden University Medical Center (LUMC)
8. Other hospital, please specify: [open-text field]

10. In which department do you work?

Multiple-choice question; 3 response options.

1. Neurology
2. Neurosurgery
3. Intensive Care Unit

11. What is your age?

Open-ended question; numeric response. [… years]

12. What is your sex?

Multiple-choice question; 4 response options.

1. Female
2. Male
3. Non-binary
4. Prefer not to say

13. What is your professional role?

Multiple-choice question; 7 response options.

1. Resident (in training or not in training)
2. Medical specialist
3. Registered nurse
4. Physician assistant
5. Nurse practitioner
6. Physician-researcher
7. Other, please specify: [open-text field]

14. How many years of experience do you have in the care of patients with intracerebral hemorrhage?

Multiple-choice question; 5 response options.

1. <1 year
2. 1–5 years
3. 6–10 years
4. 11–20 years
5. > 20 years

15. Approximately how many patients with intracerebral hemorrhage did you (co-)treat during the past month?

Multiple-choice question; 5 response options.

1. 0–2 patients
2. 3–5 patients
3. 6–10 patients
4. 11–20 patients
5. > 20 patients

Part 3: A Future Randomized Trial

The following questions concern the design of a future randomized trial of intravenous glucocorticosteroids (or another acute anti-inflammatory treatment) in the acute phase after intracerebral hemorrhage.

16. What recommendations do you have for the design of a future randomized trial of intravenous glucocorticosteroids (or another acute anti-inflammatory treatment) in the acute phase after intracerebral hemorrhage?

For example, you may provide suggestions to improve trial feasibility (informed consent procedures, trial design, inclusion and exclusion criteria, or potential barriers) or suggestions regarding intravenous glucocorticosteroids or other anti-inflammatory treatments (dose, timing, adverse effects, or blinding).

Open-ended question; optional.

17. If such a trial is initiated in the future, may we contact you with information about a randomized trial of intravenous glucocorticosteroids (or another anti-inflammatory treatment) in the acute phase after intracerebral hemorrhage?

Multiple-choice question; 2 response options.

Yes*

No

If “Yes” is selected, proceed to an open-text field entitled “Email address”.

**Supplemental table S6.**
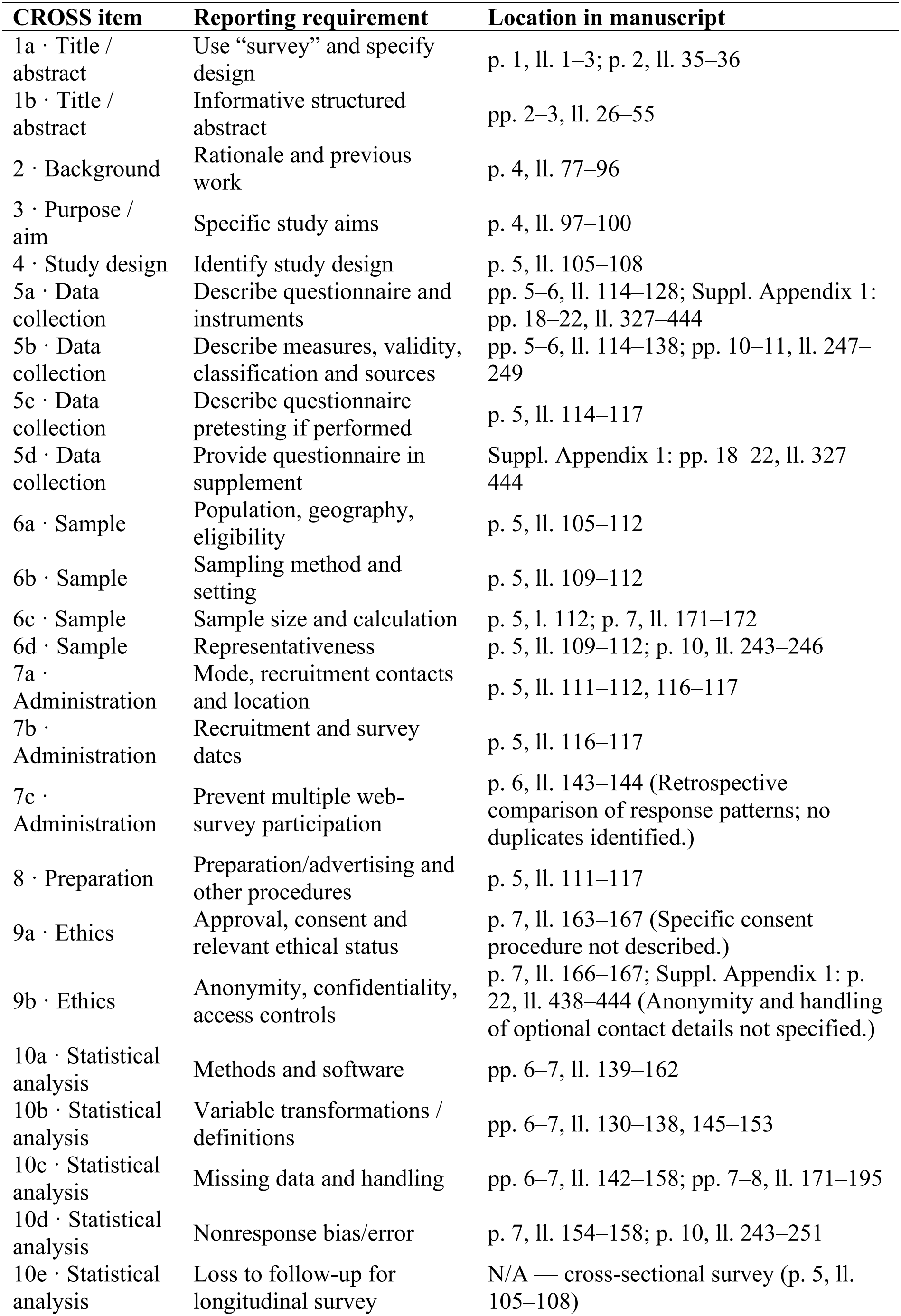
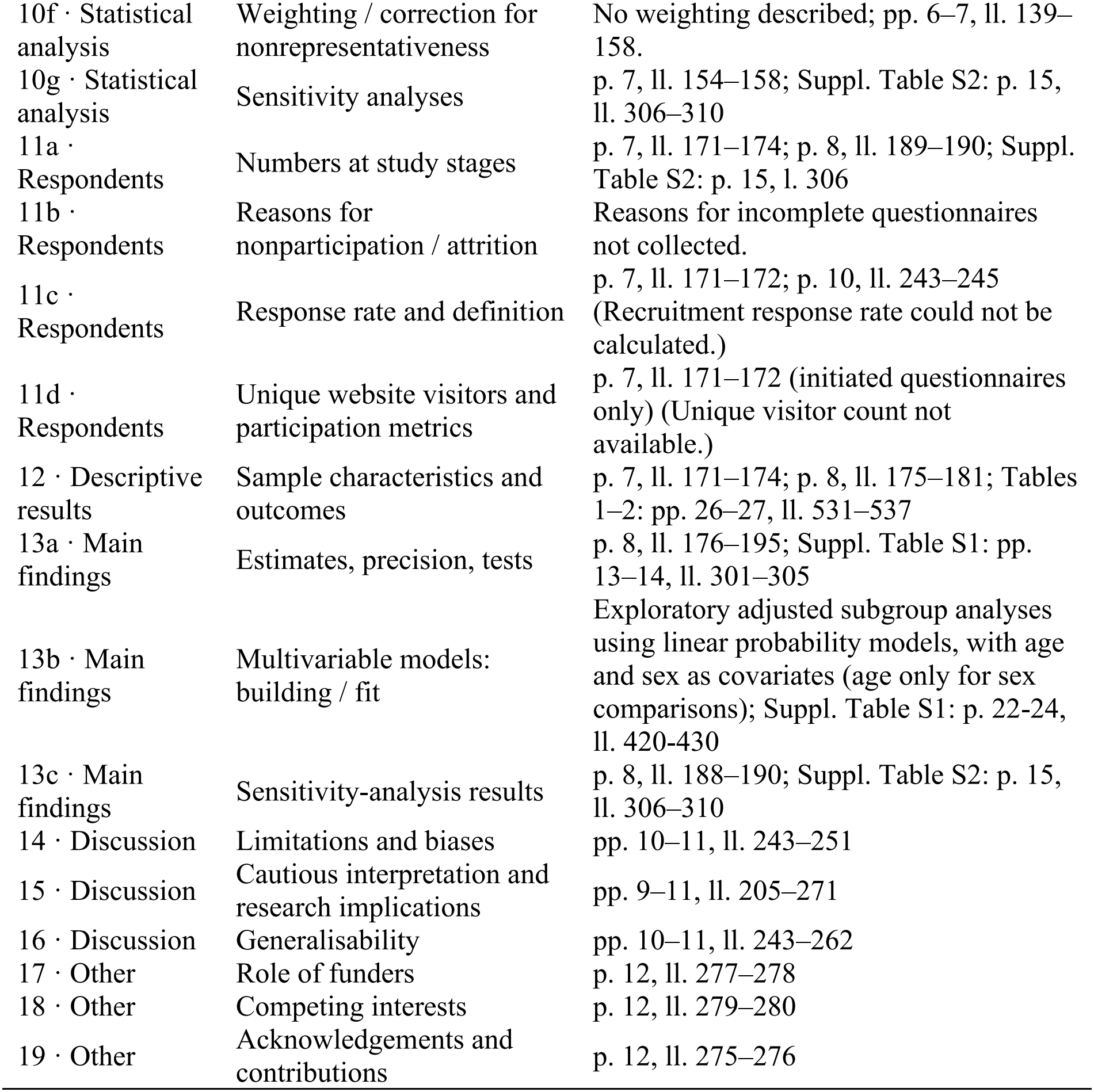
CROSS checklist.

## Notes

### Competing Interest Statement

The authors have declared no competing interest.

### Author Declarations

Formal ethics committee approval was not required for this non-WMO survey study. The study was supported by the CONTRAST Scientific Committee, as documented in a signed letter dated September 29, 2025.

