## Supplemental material for "Clinical equipoise, treatment preferences and safety concerns for intravenous glucocorticoid treatment in acute intracerebral hemorrhage: a multicenter survey of healthcare professionals"




| | Title | Page |
|---|---|---|
| **Supplemental Table S1** | Exploratory subgroup analyses | 2 |
| **Supplemental Table S2.** | Sensitivity analysis | 5 |
| **Supplemental Table S3.** | Sensitivity analysis of clinical equipoise classification excluding ‘I do not know’ responses | 6 |
| **Supplemental Table S4.** | Free-text recommendations for a future trial | 7 |
| **Supplemental Table S5.** | Treatments suggested in response to the optional open-ended question on alternative therapies | 9 |
| **Supplemental Appendix 1.** | The complete English translation of the questionnaire. | 10 |
| **Supplemental table S6.** | CROSS checklist | 15 |

### Appendix

#### Supplemental Table S1. Exploratory subgroup analyses

| Outcome | Subgroup | Group 1 [n/N (%)] | Group 2 [n/N (%)] | Unadjusted RD (95% CI), pp | Adjusted RD (95% CI), pp |
| --- | --- | --- | --- | --- | --- |
| Q1: equipoise | Professional role | Nurses: 26/35 (74.3) | Medical d.m. professionals: 73/101 (72.3) | 2.0 (-14.9 to 18.9) | 0.4 (-17.7 to 18.4) |
| | Clinical experience | ≤10 y: 56/80 (70.0) | >10 y: 43/56 (76.8) | -6.8 (-21.7 to 8.2) | -14.3 (-35.8 to 7.3) |
| | Sex | Female: 58/78 (74.4) | Male: 39/55 (70.9) | 3.4 (-12.0 to 18.9) | 3.4 (-11.9 to 18.7) |
| | Hospital type | Other hospital: 38/54 (70.4) | University medical center: 61/82 (74.4) | -4.0 (-19.4 to 11.4) | -2.2 (-18.6 to 14.2) |
| Q2: equipoise | Professional role | Nurses: 21/35 (60.0) | Medical d.m. professionals: 74/101 (73.3) | -13.3 (-31.6 to 5.1) | -13.8 (-31.9 to 4.2) |
| | Clinical experience | ≤10 y: 51/80 (63.7) | >10 y: 44/56 (78.6) | -14.8 (-29.9 to 0.2) | -2.3 (-24.4 to 19.7) |
| | Sex | Female: 58/78 (74.4) | Male: 34/55 (61.8) | 12.5 (-3.5 to 28.6) | 14.4 (-1.3 to 30.1) |
| | Hospital type | Other hospital: 41/54 (75.9) | University medical center: 54/82 (65.9) | 10.1 (-5.3 to 25.4) | 4.9 (-11.4 to 21.2) |
| Q3: equipoise | Professional role | Nurses: 27/35 (77.1) | Medical d.m. professionals: 65/101 (64.4) | 12.8 (-4.0 to 29.5) | 15.8 (-1.6 to 33.3) |
| | Clinical experience | ≤10 y: 49/80 (61.3) | >10 y: 43/56 (76.8) | -15.5 (-30.9 to -0.2) | -10.9 (-31.2 to 9.5) |
| | Sex | Female: 57/78 (73.1) | Male: 32/55 (58.2) | 14.9 (-1.4 to 31.2) | 16.4 (0.2 to 32.6) |
| | Hospital type | Other hospital: 36/54 (66.7) | University medical center: 56/82 (68.3) | -1.6 (-17.7 to 14.5) | -7.1 (-23.8 to 9.6) |
| Q4: equipoise | Professional role | Nurses: 19/35 (54.3) | Medical d.m. professionals: 62/101 (61.4) | -7.1 (-26.1 to 11.9) | -13.6 (-34.6 to 7.4) |
| | Clinical experience | ≤10 y: 46/80 (57.5) | >10 y: 35/56 (62.5) | -5.0 (-21.7 to 11.7) | -23.9 (-48.2 to 0.3) |

| | | | | | |
|---|---|---|---|---|---|
| | Sex | Female: 48/78 (61.5) | Male: 32/55 (58.2) | 3.4 (-13.6 to 20.3) | 2.7 (-14.2 to 19.6) |
| | Hospital type | Other hospital: 31/54 (57.4) | University medical center: 50/82 (61.0) | -3.6 (-20.5 to 13.3) | -1.2 (-19.4 to 16.9) |
| Q5: explicit treatment preference | Professional role | Nurses: 4/35 (11.4) | Medical d.m. professionals: 14/101 (13.9) | -2.4 (-14.9 to 10.1) | 1.7 (-11.8 to 15.2) |
| | Clinical experience | ≤10 y: 10/80 (12.5) | >10 y: 8/56 (14.3) | -1.8 (-13.5 to 9.9) | -1.5 (-20.7 to 17.8) |
| | Sex | Female: 7/78 (9.0) | Male: 11/55 (20.0) | -11.0 (-23.4 to 1.3) | -10.9 (-23.4 to 1.5) |
| | Hospital type | Other hospital: 5/54 (9.3) | University medical center: 13/82 (15.9) | -6.6 (-17.7 to 4.5) | -6.9 (-18.5 to 4.7) |
| Q6: expressed concerns | Professional role | Nurses: 5/35 (14.3) | Medical d.m. professionals: 47/101 (46.5) | -32.2 (-47.4 to -17.1) | -27.5 (-44.3 to -10.6) |
| | Clinical experience | ≤10 y: 29/80 (36.3) | >10 y: 23/56 (41.1) | -4.8 (-21.5 to 11.8) | -10.1 (-35.7 to 15.6) |
| | Sex | Female: 21/78 (26.9) | Male: 29/55 (52.7) | -25.8 (-42.3 to -9.3) | -25.9 (-42.5 to -9.4) |
| | Hospital type | Other hospital: 19/54 (35.2) | University medical center: 33/82 (40.2) | -5.1 (-21.6 to 11.5) | -4.4 (-21.4 to 12.5) |
| Q7: support for RCT | Professional role | Nurses: 26/35 (74.3) | Medical d.m. professionals: 63/101 (62.4) | 11.9 (-5.4 to 29.2) | 8.3 (-11.3 to 27.8) |
| | Clinical experience | ≤10 y: 54/80 (67.5) | >10 y: 35/56 (62.5) | 5.0 (-11.3 to 21.3) | 4.1 (-20.8 to 29.0) |
| | Sex | Female: 54/78 (69.2) | Male: 33/55 (60.0) | 9.2 (-7.3 to 25.7) | 8.6 (-8.0 to 25.2) |
| | Hospital type | Other hospital: 32/54 (59.3) | University medical center: 57/82 (69.5) | -10.3 (-26.7 to 6.2) | -7.8 (-25.4 to 9.7) |

Risk differences were calculated as the proportion in group 1 minus the proportion in group 2 and are expressed in percentage points. Unadjusted and adjusted RDs with 95% Wald confidence intervals were estimated using linear probability models with robust standard errors. Comparisons by professional role, clinical experience, and hospital type were adjusted for age and sex; comparisons by sex were adjusted for age only. Adjusted models included 133 respondents (three respondents did not disclose sex). Unadjusted comparisons based on professional role, clinical experience and hospital type included 136 respondents, while unadjusted sex comparisons included 133. All analyses were exploratory and no adjustment for multiple comparisons was applied.

Abbreviations: n, number; RD, risk difference; CI, confidence interval; pp, percentage points; y, years; ICH, intracerebral hemorrhage; RCT, randomized controlled trial.

**Supplemental Table S2. Sensitivity analysis**

| Outcome | Complete respondents (N=136), n/N (%) | All available responses, n/N (%) |
| --- | --- | --- |
| Q1 equipoise | 99/136 (72.8) | 133/184 (72.3) |
| Q2 equipoise | 95/136 (69.9) | 125/180 (69.4) |
| Q3 equipoise | 92/136 (67.6) | 115/172 (66.9) |
| Q4 equipoise | 81/136 (59.6) | 93/161 (57.8) |
| Q5 explicit treatment preference | 18/136 (13.2) | 22/163 (13.5) |
| Q6 explicit concerns adverse effects | 52/136 (38.2) | 60/151 (39.7) |
| Q7 support for RCT | 89/136 (65.4) | 92/146 (63.0) |

No p-value column is shown here because the supplied sensitivity analysis tested the original six-category Likert distributions rather than these derived binary outcomes, and several of those chi-squared tables had sparse expected counts.

Abbreviations: n, number.

**Supplemental Table S3. Sensitivity analysis of clinical equipoise classification excluding ‘I do not know’ responses**

| Statement | Primary analysis: neutral or ‘I do not know’, n/N (%) | Sensitivity analysis: neutral only, n/N (%) | Neutral, n/136 (%) | ‘I do not know’, n/136 (%) |
| --- | --- | --- | --- | --- |
| Q1. ICH care improves with glucocorticoids | 99/136 (72.8) | 31/68 (45.6) | 31/136 (22.8) | 68/136 (50.0) |
| Q2. Glucocorticoids worsen clinical outcome | 95/136 (69.9) | 28/69 (40.6) | 28/136 (20.6) | 67/136 (49.3) |
| Q3. Alternative treatments have greater potential | 92/136 (67.6) | 35/79 (44.3) | 35/136 (25.7) | 57/136 (41.9) |
| Q4. Glucocorticoids plus standard care is preferred | 81/136 (59.6) | 28/83 (33.7) | 28/136 (20.6) | 53/136 (39.0) |

In the primary analysis, neutral and ‘I do not know’ responses were classified as consistent with clinical equipoise. In the sensitivity analysis, only neutral responses were classified as consistent with equipoise, while ‘I do not know’ responses were excluded from the denominator. Consequently, denominators in the sensitivity analysis varied across statements. All analyses were based on the primary study population (N=136).

Abbreviations: ICH, intracerebral hemorrhage; n, number.

**Supplemental Table S4. Free-text recommendations for a future trial**

| Topic | Number of responses | Description | Illustrative quotation |
| --- | --- | --- | --- |
| Study design and informed consent | 17 | Suggestions focused on deferred or delayed consent, pragmatic trial procedures, broad eligibility criteria, early treatment initiation, and aspects of randomization and blinding. | *“Use deferred consent and therefore very early anti-inflammatory treatment (<6–12 h after hemorrhage). This may substantially improve the recruitment rate.”* |
| Information provision | 15 | Respondents emphasized clear information for healthcare professionals, patients and relatives, including information about the rationale for the trial, study procedures, and potential adverse effects. | *“Provide clear information to the nursing team, for example through a newsletter or clinical teaching session. Ensure good support from the researcher.”* |
| Implementation | 11 | Recommendations concerning staffing, integration of study procedures into routine clinical care, workload for participating centers, availability of study treatment, and practical support for trial delivery. | *“Appoint a research nurse for this.”* |
| Adverse effects | 7 | Respondents highlighted monitoring and management of potential glucocorticoid-related complications, including infection, hyperglycemia and other adverse effects, and suggested clear safety procedures. | *“There should be a clear protocol for managing adverse effects.”* |
| Outcome selection | 5 | Suggested outcomes included functional outcome and mortality, infectious complications, radiological measures such as edema, and inflammatory or other biological markers. | *“Mortality/mRS, with occurrence of infections as a secondary outcome.”* |
| Pharmacological considerations | 5 | Comments addressed the choice of anti-inflammatory drug, route of administration, dose and treatment duration, timing of treatment, and choice of comparator or placebo. | *“I mainly wonder why treatment should be intravenous. Oral corticosteroids have excellent bioavailability.”* |

* Illustrative quotations were translated from Dutch.

A total of 45/136 (33.1%) respondents entered text in the optional free-text field. Three responses contained no substantive recommendation (“-” or “None”), leaving 42/136 (30.9%) substantive responses for analysis. Responses could be assigned to more than one topic; therefore, topic counts do not sum to the number of respondents.

Abbreviation: h, hour; mRS, modified Rankin Scale.

#### Supplemental Table S5. Treatments suggested in response to the optional open-ended question on alternative therapies

| Suggested treatment or intervention | Respondents, n |
| --- | --- |
| Anakinra | 3 |
| Other IL-1-targeted inhibitors | 2 |
| Interleukin inhibitors, unspecified | 2 |
| Hematoma evacuation | 2 |
| Mannitol | 1 |
| Tranexamic acid | 1 |
| Blood pressure management | 1 |
| Neuroprotective agents | 1 |

Table note: Among 20 respondents in the primary analysis population who agreed or strongly agreed that alternative anti-inflammatory treatments might have greater potential (Q3), 11 provided an answer to the optional open-ended question. Responses were grouped descriptively according to the interventions mentioned. Two respondents mentioned more than one intervention; therefore, counts sum to more than 11. Not all suggested interventions were anti-inflammatory treatments.

Abbreviation: n, number; IL-1, interleukin-1.

### Supplemental Appendix 1. The complete English translation of the questionnaire.

The questionnaire was administered in Dutch. The English version below is provided for publication purposes.

Multiple-choice question; 2 response options.

Yes*

No

If “Yes” is selected, proceed to an open-text field entitled “Email address”.

**Supplemental table S6. CROSS checklist**

| CROSS item | Reporting requirement | Location in manuscript |
| --- | --- | --- |
| 1a · Title / abstract | Use “survey” and specify design | p. 1, ll. 1–3; p. 2, ll. 35–36 |
| 1b · Title / abstract | Informative structured abstract | pp. 2–3, ll. 26–55 |
| 2 · Background | Rationale and previous work | p. 4, ll. 77–96 |
| 3 · Purpose / aim | Specific study aims | p. 4, ll. 97–100 |
| 4 · Study design | Identify study design | p. 5, ll. 105–108 |
| 5a · Data collection | Describe questionnaire and instruments | pp. 5–6, ll. 114–128; Suppl. Appendix 1: pp. 18–22, ll. 327–444 |
| 5b · Data collection | Describe measures, validity, classification and sources | pp. 5–6, ll. 114–138; pp. 10–11, ll. 247–249 |
| 5c · Data collection | Describe questionnaire pretesting if performed | p. 5, ll. 114–117 |
| 5d · Data collection | Provide questionnaire in supplement | Suppl. Appendix 1: pp. 18–22, ll. 327–444 |
| 6a · Sample | Population, geography, eligibility | p. 5, ll. 105–112 |
| 6b · Sample | Sampling method and setting | p. 5, ll. 109–112 |
| 6c · Sample | Sample size and calculation | p. 5, l. 112; p. 7, ll. 171–172 |
| 6d · Sample | Representativeness | p. 5, ll. 109–112; p. 10, ll. 243–246 |
| 7a · Administration | Mode, recruitment contacts and location | p. 5, ll. 111–112, 116–117 |
| 7b · Administration | Recruitment and survey dates | p. 5, ll. 116–117 |
| 7c · Administration | Prevent multiple web-survey participation | p. 6, ll. 143–144 (Retrospective comparison of response patterns; no duplicates identified.) |
| 8 · Preparation | Preparation/advertising and other procedures | p. 5, ll. 111–117 |
| 9a · Ethics | Approval, consent and relevant ethical status | p. 7, ll. 163–167 (Specific consent procedure not described.) |
| 9b · Ethics | Anonymity, confidentiality, access controls | p. 7, ll. 166–167; Suppl. Appendix 1: p. 22, ll. 438–444 (Anonymity and handling of optional contact details not specified.) |
| 10a · Statistical analysis | Methods and software | pp. 6–7, ll. 139–162 |
| 10b · Statistical analysis | Variable transformations / definitions | pp. 6–7, ll. 130–138, 145–153 |
| 10c · Statistical analysis | Missing data and handling | pp. 6–7, ll. 142–158; pp. 7–8, ll. 171–195 |
| 10d · Statistical analysis | Nonresponse bias/error | p. 7, ll. 154–158; p. 10, ll. 243–251 |
| 10e · Statistical analysis | Loss to follow-up for longitudinal survey | N/A — cross-sectional survey (p. 5, ll. 105–108) |

| | | |
| --- | --- | --- |
| 10f · Statistical analysis | Weighting / correction for nonrepresentativeness | No weighting described; pp. 6–7, ll. 139–158. |
| 10g · Statistical analysis | Sensitivity analyses | p. 7, ll. 154–158; Suppl. Table S2: p. 15, ll. 306–310 |
| 11a · Respondents | Numbers at study stages | p. 7, ll. 171–174; p. 8, ll. 189–190; Suppl. Table S2: p. 15, l. 306 |
| 11b · Respondents | Reasons for nonparticipation / attrition | Reasons for incomplete questionnaires not collected. |
| 11c · Respondents | Response rate and definition | p. 7, ll. 171–172; p. 10, ll. 243–245 (Recruitment response rate could not be calculated.) |
| 11d · Respondents | Unique website visitors and participation metrics | p. 7, ll. 171–172 (initiated questionnaires only) (Unique visitor count not available.) |
| 12 · Descriptive results | Sample characteristics and outcomes | p. 7, ll. 171–174; p. 8, ll. 175–181; Tables 1–2: pp. 26–27, ll. 531–537 |
| 13a · Main findings | Estimates, precision, tests | p. 8, ll. 176–195; Suppl. Table S1: pp. 13–14, ll. 301–305 |
| 13b · Main findings | Multivariable models: building / fit | Exploratory adjusted subgroup analyses using linear probability models, with age and sex as covariates (age only for sex comparisons); Suppl. Table S1: p. 22-24, ll. 420-430 |
| 13c · Main findings | Sensitivity-analysis results | p. 8, ll. 188–190; Suppl. Table S2: p. 15, ll. 306–310 |
| 14 · Discussion | Limitations and biases | pp. 10–11, ll. 243–251 |
| 15 · Discussion | Cautious interpretation and research implications | pp. 9–11, ll. 205–271 |
| 16 · Discussion | Generalisability | pp. 10–11, ll. 243–262 |
| 17 · Other | Role of funders | p. 12, ll. 277–278 |
| 18 · Other | Competing interests | p. 12, ll. 279–280 |
| 19 · Other | Acknowledgements and contributions | p. 12, ll. 275–276 |
